# Disruption of household drinking water and sanitation during natural hazards in Bangladesh: a nationally representative cross-sectional analysis of the 2025 Multiple Indicator Cluster Survey

**DOI:** 10.64898/2026.12.01.26369405

**Authors:** Mohammad Khalid Hasan, Ashika Sultana, S. M. Ashraful Haque, Tanvir Ahmed, Raihan Kamal Galib, Kamran uL Baset

**Affiliations:** Department of Public Health, Independent University, Bangladesh (IUB), Dhaka, Bangladesh; Department of Critical Care Medicine, Bangladesh Institute of Research and Rehabilitation in Diabetes, Endocrine and Metabolic Disorders (BIRDEM), Dhaka, Bangladesh; Department of Medicine, Central Military Hospital, Dhaka, Bangladesh

## Abstract

Natural hazards interrupt household water and sanitation services, but the health risk depends on what households use instead. We analysed 61,207 households in the nationally representative 2025 Bangladesh Multiple Indicator Cluster Survey, the first round to record both disruption and substitution in the same households, using survey-weighted logistic regression. At least one natural hazard in the previous year was reported by 27.6% of households. Among those exposed, 27.2% could not continue using their main drinking water source. Tidal surge, drought and flood raised the odds of this loss, and windstorm or cyclone lowered them, but the strongest factor was the source itself: an improved source reduced the adjusted risk by 27.1 percentage points. Only 2.8% of households that replaced a water source used an unimproved alternative, compared with 41.0% of households that replaced a toilet, who moved to an unimproved facility or to open defecation. In 1,279 households that lost both services, this within-household difference was 36.2 percentage points. Fewer than one household in ten had taken measures to protect its water source. Water supply in Bangladesh has alternatives within reach and household sanitation does not; climate-resilient policy should protect improved water sources and provide a planned fallback for sanitation.

## Introduction

Bangladesh is among the countries most exposed to natural hazards [1]. Much of its population lives on deltaic floodplains, its coast is struck repeatedly by cyclones and tidal surges, and its north and north-west experience recurrent drought. Household water supply and sanitation lie directly in the path of these events. Water points are inundated, saline water enters shallow aquifers and ponds [2,3], and pit latrines fill or collapse [4], so the services that households depend on for safe drinking water and safe containment of excreta stop working at the time when the risk of faecal-oral disease is highest [5].

Most of what is known about this comes from assessments carried out after single events in small areas. Studies following Cyclone Aila described damaged and salinised sources in the south-west coastal belt [6], and measurement of ponds and groundwater has linked cyclone landfall to lasting salinisation of drinking water in coastal districts [3]. These studies establish that hazards damage water supplies, but they are localised, usually coastal, follow a single named event, and measure damage to infrastructure rather than the decisions households make once the damage is done.

That second step is where health risk is generated. Losing an improved water source is not in itself a health event; whether it becomes one depends on what replaces it. A household that moves from a tube well to a neighbour’s tube well has lost convenience, whereas a household that moves from a tube well to a pond has changed its exposure. The same applies to sanitation, where the alternatives range from a neighbour’s latrine to open defecation. The service ladders used by the WHO/UNICEF Joint Monitoring Programme are designed to make this distinction [7], yet substitution during hazards is rarely measured at national scale, and almost never for water and sanitation in the same households. There is reason to expect the two services to differ: drinking water in rural Bangladesh is supplied by a dense stock of largely private tube wells [2], so a household that loses one source may be within walking distance of several others, whereas a toilet is a single fixed structure serving one household with no comparable spare. Recent multi-country work on the flood resilience of household sanitation points in the same direction, identifying the absence of a usable fallback as central to sanitation failure [4]. Whether this difference exists at national scale, and how large it is, has not been quantified.

The 2025 Bangladesh Multiple Indicator Cluster Survey was the first round in the country to carry a climate-resilience module within its water and sanitation section, recording which hazards each household had experienced, whether its drinking water source and toilet had been affected, what it used instead, and whether it had taken protective measures [8]. Using these data, we aimed to identify which households lose their main drinking water source when a hazard occurs and which hazards and household characteristics determine that loss; to describe what those households use instead and how often the replacement is unsafe; to compare this with what happens when the toilet facility becomes unusable, in the households that lose both; and to describe who has taken protective measures relative to who knows of them.

## Methods

### Study design and data source

We conducted a cross-sectional secondary analysis of the household file of the Bangladesh Multiple Indicator Cluster Survey (MICS) 2025, a nationally representative household survey carried out by the Bangladesh Bureau of Statistics with technical support from UNICEF [8]. Fieldwork took place in two phases between January and June 2025, and 61,207 of 62,980 sampled households were interviewed (household response rate 99.6%) [8]. The survey used a stratified two-stage cluster design. Enumeration areas were selected within strata defined by division and by urban or rural residence, and households were selected systematically within each enumeration area. Interviews were completed in 61,207 households, which form the analytic sample. Fig 1 shows the derivation of the analytic sample and of every analysis subsample. Reporting follows the STROBE statement for cross-sectional studies [9].

**Fig 1.**
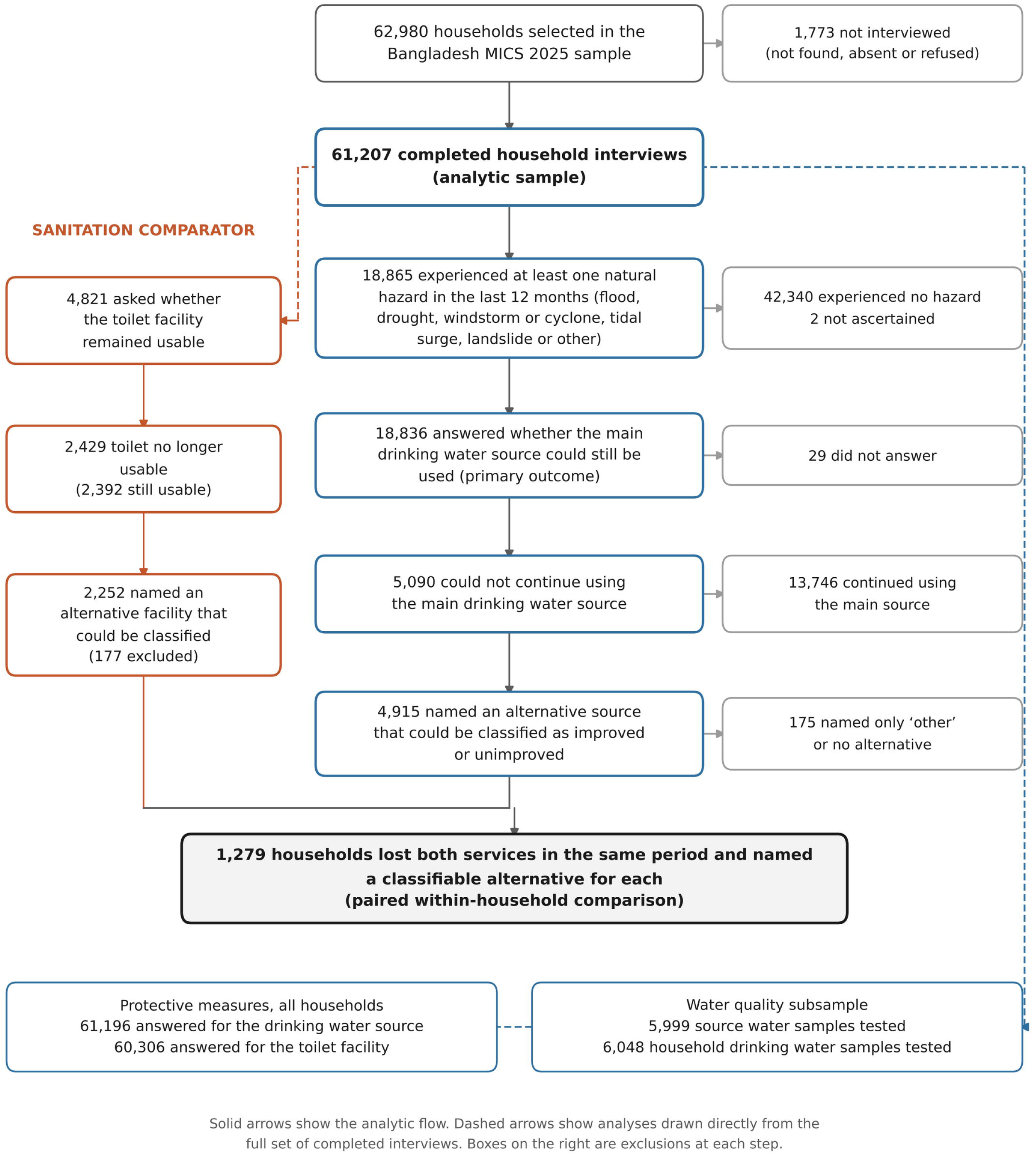
Derivation of the analytic sample and of each analysis subsample, Bangladesh MICS 2025. The drinking water pathway is shown in the centre with exclusions at each step on the right. The sanitation comparator is shown on the left; those questions were asked only of households reporting an excreta release event in the last year or a hazard affecting the toilet, so that branch starts from the full set of completed interviews rather than from the hazard-exposed group. Analyses of protective measures and of water quality were drawn directly from the completed interviews and are shown at the foot of the diagram. The adjusted model for the primary outcome was fitted on 18,828 of the 18,836 households with the outcome recorded, after excluding those with a missing covariate.

The 2025 round was the first in Bangladesh to carry a climate-resilience module within the water and sanitation section. All households were asked whether they had experienced specified natural hazards in the previous 12 months, whether their main drinking water source and toilet facility had been affected, what they used instead, and whether they knew of and had taken measures to protect each service.

This analysis addresses the disruption of drinking water: which households lost their main source, what determined that loss, what they used instead, and who had taken protective measures. Disruption of sanitation is reported descriptively, as a comparator against which the drinking water findings can be interpreted, and is not modelled. Enumeration of *Escherichia coli* in the water quality subsample is reported as supplementary material.

### Study population

All 61,207 households with a completed interview were eligible. The primary outcome was asked only of households that reported experiencing at least one natural hazard, and was answered by 18,836 of the 18,865 such households. Questions about the alternative drinking water source were asked of households that could not continue using their main source. The sanitation questions followed a different route, described below.

### Natural hazard exposure

Households were asked whether they had experienced each of six events in the previous 12 months: flood, drought, windstorm or cyclone, tidal surge, landslide, and other events. For each event reported, a further question asked whether the household’s main drinking water source had been affected, and a parallel question asked whether the toilet facility had been affected. We analysed the four hazards with sufficient numbers for modelling as separate non-exclusive indicators and also derived an indicator of having experienced at least one of the six events. Households could report more than one hazard: among those exposed, 12,794 reported one of the four modelled hazard types, 4,313 two, 1,474 three and 86 four . Each hazard indicator in a multivariable model therefore estimates the contribution of that hazard with the others held constant.

Hazard exposure was self-reported, referred to the household’s own experience rather than to an independently measured event, and carried a 12-month recall period. The survey was not linked to external meteorological or flood-extent data.

### Operational definitions

#### Natural hazard experienced

a household report of having experienced flood, drought, windstorm or cyclone, tidal surge, landslide, or another natural event in the 12 months before the interview.

#### Main drinking water source affected

a household report that the hazard had affected the source from which the household usually obtained its drinking water.

#### Unable to continue using the main drinking water source (primary outcome)

a household report that, during or after the hazard, the household could not go on using its usual main drinking water source. A household answering that it could continue was classified as not having the outcome, and a response of do not know was treated as missing.

#### Improved drinking water source

water piped into the dwelling, yard or plot, piped to a neighbour, a public tap or standpipe, a tube well or borehole, a protected dug well, a protected spring, rainwater, tanker-truck or cart with a small tank, a water kiosk, or packaged water including bottled water, sachet water and refill from a large bottle or dispenser. Unimproved sources were unprotected dug wells, unprotected springs and surface water. The classification follows the WHO/UNICEF Joint Monitoring Programme [7].

#### Unimproved alternative drinking water source (secondary outcome)

among households that could not continue using their main source and named an alternative that could be classified, an alternative falling in the unimproved category above.

#### Toilet facility no longer usable (sanitation comparator)

a household report that, after the event, the toilet facility could no longer be used.

#### Improved sanitation facility

flush or pour-flush to a piped sewer, septic tank or pit latrine, a ventilated improved pit latrine, a pit latrine with a slab, a twin-pit latrine with a slab, a composting toilet, or a container-based system. Unimproved facilities were pit latrines without a slab or open pits, hanging latrines, buckets, flush to an open drain, flush to a covered drain and flush to an unknown destination. No facility, bush or field was classified as open defecation [7]. *Unclassifiable alternative:* a response of other, which could not be assigned to the improved or the unimproved category. Such responses were excluded from the improved and unimproved indicators for both services, so that the two services were classified on the same rule, but were retained in the descriptive distribution of alternatives. Because responses of other were commoner for sanitation (7.8% of alternatives named) than for water (0.7%), we also report the comparison with other counted as unimproved for sanitation.

#### Knows of a protective measure

a household report of knowing of any measure that could be taken to protect the drinking water source, or separately the toilet facility, from natural hazards. A response of do not know was treated as not knowing.

#### Protective measure taken

a household report of having taken any such measure. This was asked of all households, irrespective of hazard experience.

#### Paired subsample

households that both could not continue using their main drinking water source and had their toilet facility become unusable during the same 12-month recall period, and that named a classifiable alternative for each service (n = 1,279).

#### Escherichia coli detected

at least one colony-forming unit of *E. coli* per 100 mL in a sample of water taken from the household’s source, or separately from a glass of water as the household would give it to a child to drink. A result recorded as more than 100 colony-forming units was retained; results recorded as unreadable or lost were treated as missing.

### Denominator for the sanitation comparator

The denominator for the sanitation comparator requires care and is not the whole sample. The question on whether the toilet remained usable was asked of households that reported either an excreta release event in the previous year or a hazard affecting the toilet, and the release-event question was itself asked only of households with particular containment types. It was answered by 4,821 households, of whom 3,227 had reported a hazard affecting the toilet and 1,594 had not, having entered through the release-event route. The resulting prevalence therefore describes a selected group, and we report it both within that group and as a proportion of all households. Because this denominator is not comparable with the denominator for the drinking water outcomes, the comparison between water and sanitation is drawn only at the stage at which the denominators are alike in kind, namely the proportion of substitutes that were unimproved among households that had to substitute, and within the paired subsample.

### Covariates

Covariates were chosen in advance as plausible determinants of both hazard impact and water and sanitation conditions: urban or rural residence, division, household wealth quintile, education of the household head, household size, and whether the main drinking water source was improved. For the outcome of having taken measures to protect the toilet facility, the water source indicator was replaced by whether the sanitation facility was improved. No covariate was selected on the basis of a P value, a change in the effect estimate, or model fit.

### Statistical analysis

Data were analysed in Python version 3.11 using pandas 3.0.5, NumPy 2.5.3 and matplotlib 3.11.2. Categorical variables were summarised as unweighted counts with weighted percentages and 95% confidence intervals. All estimates incorporated the household sample weights, clusters as primary sampling units and the design strata, with variances obtained by Taylor linearisation and subpopulation estimation on the full household file [10], so that all sampled clusters were retained in the variance calculation. Confidence intervals used the t distribution with 3,018 degrees of freedom, equal to 3,149 clusters minus 131 strata. Analyses of the water quality subsample used the corresponding source and household water quality weights.

Factors associated with each outcome were examined by survey-weighted logistic regression and reported as adjusted odds ratios with 95% confidence intervals and exact P values. The model for the primary outcome included the four hazard indicators, residence, division, wealth quintile, education of the household head, household size and whether the main drinking water source was improved, all entered simultaneously. For the primary outcome we also estimated adjusted risk differences in percentage points by marginal standardisation over the observed covariate distribution, with delta-method confidence intervals [11]. The model for use of an unimproved alternative source was restricted to flood, residence and wealth quintile because only 215 events were available, which would otherwise have given fewer than 10 events per parameter; division for that outcome is reported descriptively.

To compare the two services on a common denominator we restricted the analysis to the paired subsample defined above and estimated the within-household difference between the two indicators of an unimproved substitute as the design-weighted mean of their difference, with a Taylor linearisation standard error. This was the only comparison made directly between the water and the sanitation findings.

Analyses were complete case. Missingness was 0.2% for the primary outcome among eligible households and below 1.5% for the protective measure outcomes. Each derived indicator was compared with the published national estimate before any association was examined: the proportion of the household population unable to continue using the main drinking water source was 27.4% in this analysis and 27.4% in the national report [8]. Two-sided P values below .05 were considered statistically significant. No correction for multiplicity was applied, because the study examines a set of determinants rather than a single exposure; interpretation therefore rests on the size and precision of the estimates rather than on significance thresholds.

### Ethical considerations

This analysis used anonymised, publicly archived survey data and involved no contact with participants. The Bangladesh MICS 2025 obtained ethical approval and informed consent from all respondents as described in the survey report [8].

## Results

### Hazard exposure and household characteristics

Of 61,207 households, 18,865 (weighted 27.6%, 95% CI 26.9 to 28.4) reported experiencing at least one natural hazard in the 12 months before the survey. Flood was the commonest (14.8%), followed by windstorm or cyclone (11.1%) and drought (10.7%); tidal surge (1.0%) and landslide (0.3%) were uncommon.

Table 1 presents household characteristics by hazard exposure. Exposed households were more often rural (77.1% compared with 67.3%) and were concentrated in Chattogram (28.9% compared with 14.4%) and Barishal (10.4% compared with 3.5%). They were poorer and were slightly less likely to use an improved drinking water source. Experiencing a hazard was not the same as losing a service, and the gap between the two differed sharply by hazard type (Table 2). Among households that experienced a flood, 34.4% reported that their main drinking water source had been affected, and among those experiencing drought 40.8%, but among those experiencing a windstorm or cyclone only 7.7%. Across all hazards, 9.7% of all households reported that their main drinking water source had been affected.

**Table 1.** Household characteristics by whether any natural hazard was experienced in the last 12 months, Bangladesh MICS 2025.

| **Characteristic** | **Experienced a hazard (n = 18865)** | **No hazard (n = 42340)** | **All (n = 61207)** |
|---|---|---|---|
| **Residence** |  |  |  |
| Urban | 22.9 | 32.7 | 30.0 |
| Rural | 77.1 | 67.3 | 70.0 |
| **Division** |  |  |  |
| Barishal | 10.4 | 3.5 | 5.4 |
| Chattogram | 28.9 | 14.4 | 18.4 |
| Dhaka | 11.0 | 32.8 | 26.8 |
| Khulna | 13.8 | 10.7 | 11.6 |
| Mymensingh | 7.7 | 7.7 | 7.7 |
| Rajshahi | 10.0 | 15.0 | 13.6 |
| Rangpur | 10.0 | 11.6 | 11.2 |
| Sylhet | 8.3 | 4.3 | 5.4 |
| **Wealth quintile** |  |  |  |
| Poorest | 27.7 | 20.0 | 22.1 |
| Second | 22.2 | 18.6 | 19.6 |
| Middle | 19.2 | 19.2 | 19.2 |
| Fourth | 17.5 | 20.4 | 19.6 |
| Richest | 13.5 | 21.8 | 19.5 |
| **Education of household head** |  |  |  |
| Pre-primary or none | 31.1 | 30.2 | 30.5 |
| Primary | 28.2 | 25.4 | 26.2 |
| Lower secondary | 13.3 | 13.1 | 13.2 |
| Secondary | 15.2 | 15.1 | 15.1 |
| Higher secondary | 6.0 | 7.3 | 6.9 |
| Higher | 6.3 | 8.9 | 8.2 |
| **Household size** |  |  |  |
| 1-3 members | 34.7 | 39.3 | 38.0 |
| 4-5 members | 46.6 | 44.8 | 45.3 |
| 6+ members | 18.8 | 15.9 | 16.7 |
| **Water and sanitation** |  |  |  |
| Improved main drinking water source | 98.4 | 99.3 | 99.0 |
| Improved sanitation facility | 90.5 | 88.9 | 89.3 |
| **Other characteristics** |  |  |  |
| Ethnic minority household | 0.9 | 0.7 | 0.7 |

Values are weighted column percentages; group sizes are unweighted. Percentages may not sum to 100 because of rounding and missing values.

**Table 2.** Natural hazards experienced in the last 12 months and effect on the main drinking water source.

| **Hazard** | **Households experiencing, n** | **Experienced, % (95% CI)** | **Households reporting the water source affected, n** | **Source affected, % of all households (95% CI)** | **Source affected, % of those experiencing (95% CI)** |
|---|---|---|---|---|---|
| Flood | 10092 | 14.8 (14.1 to 15.5) | 3494 | 5.1 (4.7 to 5.5) | 34.4 (32.6 to 36.3) |
| Drought | 6831 | 10.7 (10.3 to 11.2) | 2809 | 4.4 (4.1 to 4.7) | 40.8 (38.9 to 42.8) |
| Windstorm or cyclone | 8347 | 11.1 (10.8 to 11.5) | 821 | 0.9 (0.8 to 0.9) | 7.7 (6.8 to 8.5) |
| Tidal surge | 916 | 1.0 (0.9 to 1.1) | 182 | 0.2 (0.1 to 0.2) | 18.6 (14.5 to 22.6) |
| Landslide | 274 | 0.3 (0.2 to 0.3) | 66 | 0.0 (0.0 to 0.1) | 16.8 (10.0 to 23.7) |
| Any of the above | 18865 | 27.6 (26.9 to 28.4) | 6561 | 9.7 (9.3 to 10.2) | 35.3 (34.0 to 36.5) |

Households could report more than one hazard, so categories are not mutually exclusive.

### Loss of the main drinking water source

Among the 18,836 hazard-exposed households answering the question, 27.2% (95% CI 26.1 to 28.3) could not continue using their main drinking water source. This corresponds to 27.4% of the household population, matching the published national estimate. Table 3 gives the prevalence of each outcome with its denominator. The proportion was 58.7% among households that reported their source had been affected and 10.0% among those that did not, indicating that the two questions capture related but distinct experiences. Unadjusted prevalence was 31.9% after flood, 27.9% after drought, 27.9% after tidal surge and 17.7% after windstorm or cyclone, and 52.2% among households using an unimproved main source compared with 26.8% among those using an improved one.

**Table 3.** Prevalence of each outcome and of the sanitation comparator, with its denominator.

| **Outcome** | **Denominator** | **n** | **% (95% CI)** |
|---|---|---|---|
| Could not continue using the main drinking water source | Households experiencing >=1 hazard | 18836 | 27.2 (26.1 to 28.3) |
| Alternative source used was unimproved | Households that could not continue and named a classifiable alternative | 4915 | 2.8 (2.2 to 3.3) |
| Toilet facility no longer usable | Households asked the question (see Methods) | 4821 | 49.9 (47.6 to 52.2) |
| Toilet facility no longer usable | All households | 61207 | 3.6 (3.3 to 3.9) |
| Alternative sanitation used was unimproved or open defecation | Households whose toilet became unusable and named a classifiable alternative | 2252 | 41.0 (37.9 to 44.0) |
| Knows measures to protect the drinking water source | All households | 61186 | 18.1 (17.7 to 18.6) |
| Has taken measures to protect the drinking water source | All households | 61196 | 9.2 (8.9 to 9.6) |
| Knows measures to protect the toilet facility | All households | 60307 | 18.9 (18.5 to 19.4) |
| Has taken measures to protect the toilet facility | All households | 60306 | 10.9 (10.6 to 11.2) |

Denominators differ by outcome because of the questionnaire routing described in the Methods. The two rows for an unusable toilet show the same 2,429 households expressed against different denominators. Responses of ‘other’ are excluded from the improved and unimproved indicators for both services.

### Determinants of losing the main drinking water source

Table 4 and Fig 2 report the fully adjusted model. Drought (adjusted odds ratio 1.56, 95% CI 1.37 to 1.77; adjusted risk difference +8.2 percentage points), tidal surge (1.63, 1.27 to 2.09; +9.7 points) and flood (1.39, 1.22 to 1.59; +6.1 points) each independently raised the odds of losing the source. Windstorm or cyclone ran in the opposite direction (0.43, 0.39 to 0.48; -14.8 points), consistent with the unadjusted pattern and with wind damaging dwellings and structures rather than groundwater supplies. The strongest single determinant was the type of source. Households using an improved main source had less than a third of the odds of losing it (0.28, 0.21 to 0.38), an adjusted risk difference of -27.1 percentage points (-34.0 to -20.2). There was a clear wealth gradient, with the richest quintile at 0.64 (0.54 to 0.78) relative to the poorest, a difference of -7.5 percentage points. Geography mattered independently of both: compared with Dhaka, the odds were 2.70 (2.14 to 3.41) in Chattogram, 1.71 (1.31 to 2.24) in Mymensingh, 1.70 (1.29 to 2.25) in Sylhet and 1.59 (1.25 to 2.02) in Rangpur. Urban residence and household size showed no association, and education of the household head showed no consistent gradient.

**Fig 2.**
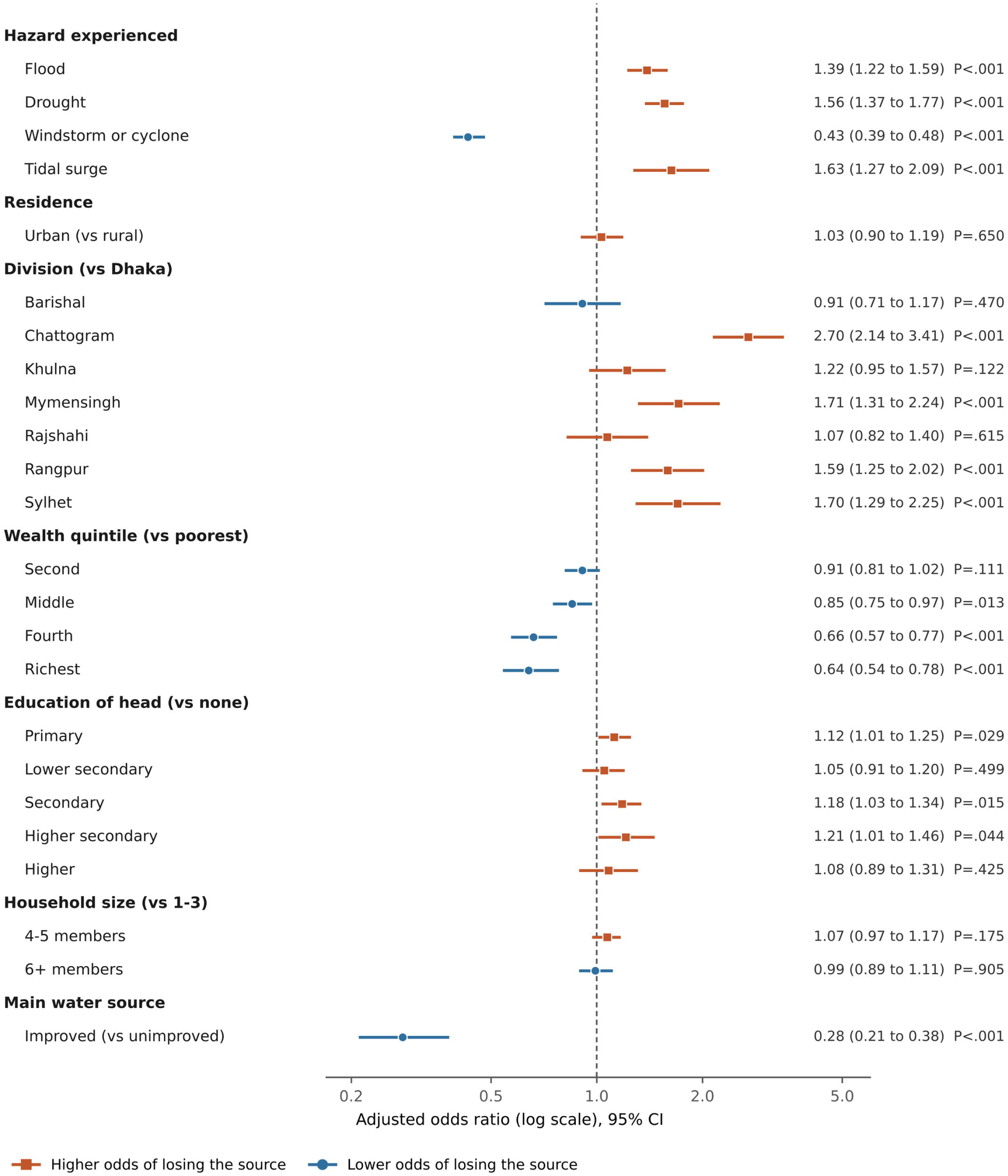
Adjusted odds ratios for being unable to continue using the main drinking water source among households that experienced a natural hazard (n = 18,828). All variables were entered simultaneously; the four hazards are non-exclusive indicators, so each is adjusted for the others. Squares mark estimates above 1.0 and circles estimates below 1.0; horizontal lines are 95% confidence intervals and the dashed line marks the null. The x axis is on a logarithmic scale. Exact estimates and P values are printed beside each row and are also given in Table 4.

**Table 4.** Determinants of being unable to continue using the main drinking water source among households that experienced a natural hazard (n = 18828).

| **Variable** | **Adjusted OR (95% CI)** | **P** | **Adjusted risk difference, percentage points (95% CI)** |
|---|---|---|---|
| Flood | 1.39 (1.22 to 1.59) | <0.001 | +6.1 (+3.7 to +8.5) |
| Drought | 1.56 (1.37 to 1.77) | <0.001 | +8.2 (+5.8 to +10.5) |
| Windstorm or cyclone | 0.43 (0.39 to 0.48) | <0.001 | -14.8 (-16.6 to -13.1) |
| Tidal surge | 1.63 (1.27 to 2.09) | <0.001 | +9.7 (+4.5 to +14.9) |
| Urban residence (vs rural) | 1.03 (0.90 to 1.19) | 0.650 | +0.6 (-2.0 to +3.1) |
| Barishal (vs Dhaka) | 0.91 (0.71 to 1.17) | 0.470 | -1.7 (-6.1 to +2.8) |
| Chattogram (vs Dhaka) | 2.70 (2.14 to 3.41) | <0.001 | +19.6 (+14.8 to +24.3) |
| Khulna (vs Dhaka) | 1.22 (0.95 to 1.57) | 0.122 | +3.7 (-1.1 to +8.5) |
| Mymensingh (vs Dhaka) | 1.71 (1.31 to 2.24) | <0.001 | +10.6 (+5.1 to +16.2) |
| Rajshahi (vs Dhaka) | 1.07 (0.82 to 1.40) | 0.615 | +1.3 (-3.8 to +6.3) |
| Rangpur (vs Dhaka) | 1.59 (1.25 to 2.02) | <0.001 | +9.1 (+4.2 to +13.9) |
| Sylhet (vs Dhaka) | 1.70 (1.29 to 2.25) | <0.001 | +10.5 (+4.7 to +16.2) |
| Second (vs poorest) | 0.91 (0.81 to 1.02) | 0.111 | -1.7 (-3.7 to +0.4) |
| Middle (vs poorest) | 0.85 (0.75 to 0.97) | 0.013 | -2.9 (-5.1 to -0.7) |
| Fourth (vs poorest) | 0.66 (0.57 to 0.77) | <0.001 | -7.2 (-9.7 to -4.7) |
| Richest (vs poorest) | 0.64 (0.54 to 0.78) | <0.001 | -7.5 (-10.5 to -4.6) |
| Primary (vs none) | 1.12 (1.01 to 1.25) | 0.029 | +2.1 (+0.2 to +4.1) |
| Lower secondary (vs none) | 1.05 (0.91 to 1.20) | 0.499 | +0.9 (-1.7 to +3.4) |
| Secondary (vs none) | 1.18 (1.03 to 1.34) | 0.015 | +3.0 (+0.5 to +5.5) |
| Higher secondary (vs none) | 1.21 (1.01 to 1.46) | 0.044 | +3.6 (+0.0 to +7.3) |
| Higher (vs none) | 1.08 (0.89 to 1.31) | 0.425 | +1.5 (-2.2 to +5.1) |
| 4-5 members (vs 1-3) | 1.07 (0.97 to 1.17) | 0.175 | +1.2 (-0.5 to +2.9) |
| 6+ members (vs 1-3) | 0.99 (0.89 to 1.11) | 0.905 | -0.1 (-2.2 to +2.0) |
| Improved main water source (vs unimproved) | 0.28 (0.21 to 0.38) | <0.001 | -27.1 (-34.0 to -20.2) |

All variables are entered simultaneously. Hazards are non-exclusive indicators, so each estimate is adjusted for the others. Risk differences are average marginal effects. OR, odds ratio.

### What households used instead

Of the 5,090 households that could not continue using their main source, 4,915 named an alternative that could be classified, and almost all of those alternatives were improved: only 2.8% (95% CI 2.2 to 3.3) were unimproved. Households moved mainly to shallow tube wells (40.2%), deep tube wells (20.5%), a neighbour’s piped supply (16.5%) and rainwater (10.9%), with packaged water accounting for a further 19.2% across bottled, sachet and dispenser refill. Surface water was named by 2.2% and unprotected wells by 0.5%. The upper panel of Table 5 gives the full distribution. Use of an unimproved alternative was nevertheless concentrated. It was reported by 13.3% of affected households in Sylhet and 8.4% in Barishal, compared with 0.3% in Dhaka and none in Rangpur. In the reduced model fitted because of the small number of events (Table 6), flood was associated with an unimproved alternative (2.33, 1.44 to 3.79) and there was a steep wealth gradient, the richest quintile standing at 0.15 (0.06 to 0.41) relative to the poorest.

**Table 5.** Alternatives used by households that lost their main drinking water source and by households whose toilet facility became unusable.

| **Alternative used** | **Classification** | **n** | % |
|---|---|---|---|
| Alternative drinking water source, households that could not continue using their main source (n = 4,915) |  |  |  |
| Tube well or borehole (shallow) | Improved | 1811 | 40.2 |
| Tube well or borehole (deep) | Improved | 1080 | 20.5 |
| Piped to neighbour | Improved | 716 | 16.5 |
| Rainwater | Improved | 692 | 10.9 |
| Bottled water | Improved | 481 | 9.5 |
| Sachet water | Improved | 344 | 6.7 |
| Piped into dwelling | Improved | 161 | 4.0 |
| Piped to yard or plot | Improved | 133 | 3.3 |
| Large bottle or dispenser refill | Improved | 125 | 3.0 |
| Surface water | Unimproved | 125 | 2.2 |
| Public tap or standpipe | Improved | 61 | 1.4 |
| Other | Not classified | 36 | 0.7 |
| Unprotected well | Unimproved | 69 | 0.5 |
| Protected well | Improved | 22 | 0.3 |
| Water kiosk | Improved | 13 | 0.3 |
| Unprotected spring | Unimproved | 39 | 0.2 |
| Cart with small tank | Improved | 10 | 0.1 |
| Alternative sanitation facility, households whose toilet became unusable (n = 2,429) |  |  |  |
| Flush to septic tank | Improved | 561 | 22.7 |
| Pit latrine with slab | Improved | 456 | 20.7 |
| Hanging toilet or latrine | Unimproved | 414 | 16.9 |
| No facility, bush or field | Open defecation | 253 | 11.3 |
| Flush to pit latrine | Improved | 250 | 9.3 |
| Other | Not classified | 194 | 7.8 |
| Bucket | Unimproved | 114 | 3.9 |
| Pit latrine without slab or open pit | Unimproved | 89 | 3.4 |
| Ventilated improved pit latrine | Improved | 59 | 2.7 |
| Flush, destination unknown | Unimproved | 58 | 2.2 |
| Twin pit latrine with slab | Improved | 58 | 2.1 |
| Flush to open drain | Unimproved | 23 | 1.0 |
| Container based sanitation | Improved | 12 | 0.5 |
| Flush to covered drain | Unimproved | 12 | 0.4 |
| Composting toilet | Improved | 10 | 0.3 |

Households could name more than one alternative, so percentages sum to more than 100. Percentages are weighted and are calculated among the households shown in each panel heading. Classification follows the WHO/UNICEF Joint Monitoring Programme. Open defecation is shown separately from unimproved facilities but is counted with them in the analysis.

**Table 6.** Adjusted models for the secondary outcomes.

| **Variable** | **Adjusted OR (95% CI)** | **P** |
|---|---|---|
| **Unimproved alternative drinking water source (n = 4915, 215 events)** |  |  |
| Flood | 2.33 (1.44 to 3.79) | <0.001 |
| Urban residence (vs rural) | 0.75 (0.41 to 1.39) | 0.364 |
| Second (vs poorest) | 0.71 (0.46 to 1.09) | 0.117 |
| Middle (vs poorest) | 0.43 (0.25 to 0.75) | 0.003 |
| Fourth (vs poorest) | 0.34 (0.16 to 0.74) | 0.006 |
| Richest (vs poorest) | 0.15 (0.06 to 0.41) | <0.001 |
| **Has taken measures to protect the drinking water source (n = 61166)** |  |  |
| Experienced >=1 hazard in the last 12 months | 1.58 (1.46 to 1.71) | <0.001 |
| Urban residence (vs rural) | 0.79 (0.72 to 0.88) | <0.001 |
| Barishal (vs Dhaka) | 3.63 (3.22 to 4.10) | <0.001 |
| Chattogram (vs Dhaka) | 0.82 (0.72 to 0.94) | 0.005 |
| Khulna (vs Dhaka) | 0.92 (0.77 to 1.09) | 0.325 |
| Mymensingh (vs Dhaka) | 2.39 (2.04 to 2.80) | <0.001 |
| Rajshahi (vs Dhaka) | 1.39 (1.21 to 1.60) | <0.001 |
| Rangpur (vs Dhaka) | 0.76 (0.63 to 0.92) | 0.005 |
| Sylhet (vs Dhaka) | 2.24 (1.96 to 2.56) | <0.001 |
| Second (vs poorest) | 1.30 (1.18 to 1.43) | <0.001 |
| Middle (vs poorest) | 1.52 (1.37 to 1.70) | <0.001 |
| Fourth (vs poorest) | 1.79 (1.59 to 2.01) | <0.001 |
| Richest (vs poorest) | 2.06 (1.81 to 2.35) | <0.001 |
| Primary (vs none) | 1.27 (1.16 to 1.40) | <0.001 |
| Lower secondary (vs none) | 1.18 (1.05 to 1.32) | 0.004 |
| Secondary (vs none) | 1.28 (1.15 to 1.43) | <0.001 |
| Higher secondary (vs none) | 1.34 (1.17 to 1.54) | <0.001 |
| Higher (vs none) | 1.40 (1.22 to 1.60) | <0.001 |
| 4-5 members (vs 1-3) | 1.05 (0.97 to 1.12) | 0.221 |
| 6+ members (vs 1-3) | 1.10 (1.00 to 1.20) | 0.046 |
| Improved main water source (vs unimproved) | 0.70 (0.48 to 1.01) | 0.057 |
| **Has taken measures to protect the toilet facility (n = 60279)** |  |  |
| Experienced >=1 hazard in the last 12 months | 1.35 (1.25 to 1.45) | <0.001 |
| Urban residence (vs rural) | 0.74 (0.68 to 0.82) | <0.001 |
| Barishal (vs Dhaka) | 4.40 (3.97 to 4.88) | <0.001 |
| Chattogram (vs Dhaka) | 0.96 (0.85 to 1.09) | 0.539 |
| Khulna (vs Dhaka) | 1.38 (1.22 to 1.57) | <0.001 |
| Mymensingh (vs Dhaka) | 1.97 (1.70 to 2.28) | <0.001 |
| Rajshahi (vs Dhaka) | 1.26 (1.09 to 1.44) | 0.001 |
| Rangpur (vs Dhaka) | 0.68 (0.57 to 0.82) | <0.001 |
| Sylhet (vs Dhaka) | 1.78 (1.57 to 2.03) | <0.001 |
| Second (vs poorest) | 1.33 (1.20 to 1.47) | <0.001 |
| Middle (vs poorest) | 1.82 (1.64 to 2.02) | <0.001 |
| Fourth (vs poorest) | 2.29 (2.05 to 2.56) | <0.001 |
| Richest (vs poorest) | 2.69 (2.38 to 3.05) | <0.001 |
| Primary (vs none) | 1.17 (1.07 to 1.27) | <0.001 |
| Lower secondary (vs none) | 1.22 (1.10 to 1.35) | <0.001 |
| Secondary (vs none) | 1.22 (1.10 to 1.34) | <0.001 |
| Higher secondary (vs none) | 1.22 (1.08 to 1.39) | 0.002 |
| Higher (vs none) | 1.34 (1.18 to 1.51) | <0.001 |
| 4-5 members (vs 1-3) | 1.04 (0.98 to 1.11) | 0.200 |
| 6+ members (vs 1-3) | 1.07 (0.98 to 1.16) | 0.127 |
| Improved sanitation facility (vs unimproved) | 1.78 (1.54 to 2.05) | <0.001 |

The model for an unimproved alternative water source is restricted to flood, residence and wealth quintile because only 215 events were available; division for that outcome is reported descriptively in the text. The two protective measure models are fitted on all households. OR, odds ratio.

Sanitation behaved differently. Among the 4,821 households asked whether their toilet facility remained usable, 49.9% (47.6 to 52.2) reported that it did not, which is 3.6% (3.3 to 3.9) of all households; because of the routing described in the Methods these two figures describe the same 2,429 households against different denominators, and neither is comparable with the drinking water denominators. What is comparable is what households did next. Of the 2,429 households whose toilet became unusable, 2,252 named an alternative that could be classified, and 41.0% (37.9 to 44.0) of those moved to an unimproved facility or to open defecation. The alternatives named included a flush to septic tank (22.7%) and a pit latrine with slab (20.7%), but also a hanging latrine (16.9%), no facility at all (11.3%) and a bucket (3.9%). The lower panel of Table 5 gives the full distribution.

The two services can be compared directly in the households that lost both. Among the 1,279 households that could not continue using their main drinking water source, also had their toilet become unusable in the same 12-month period, and named a classifiable alternative for each, 3.9% (2.6 to 5.1) substituted an unimproved water source while 40.1% (36.3 to 43.9) substituted an unimproved sanitation facility or open defecation, a within-household difference of 36.2 percentage points (32.5 to 39.9; P<0.001), shown in Fig 3. Counting responses of ‘other’ as unimproved for sanitation, as some classifications do, widened the difference to 38.8 percentage points (35.2 to 42.4).

**Fig 3.**
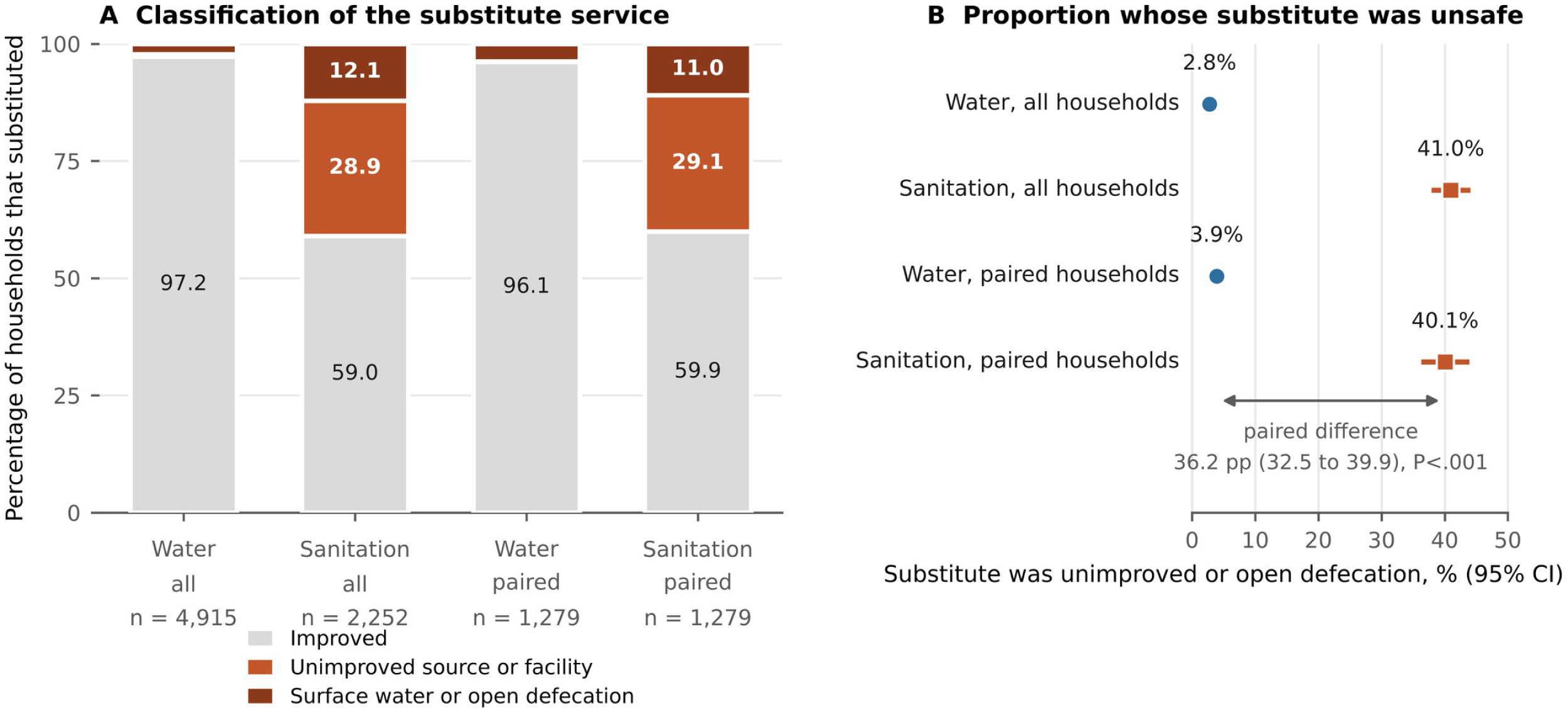
The asymmetry between water and sanitation substitution. Panel A shows how the substitute service was classified under the WHO/UNICEF Joint Monitoring Programme definitions, among households that had to substitute; the darkest band is surface water for the drinking water bars and open defecation for the sanitation bars. Panel B shows the proportion whose substitute was unimproved or open defecation, with 95% confidence intervals, and the paired within-household difference among the 1,279 households that lost both services in the same 12-month period and named a classifiable alternative for each. Segment labels below 4% are omitted from Panel A for legibility. Responses of ‘other’ could not be classified and are excluded from both services.

Replacement of the drinking water source was not accompanied by detectable deterioration in water quality. In the water quality subsample, any *Escherichia coli* was found in 47.6% of source samples and 84.5% of samples taken from a glass of household drinking water, but contamination was no more common in hazard-exposed than in unexposed households, at source (adjusted odds ratio 1.10, 95% CI 0.96 to 1.27; P=0.166) or at the point of use (1.03, 0.84 to 1.26; P=0.804), and the same held for households reporting that their source had been affected and for those that could not continue using it. With about 6,000 tested samples no association was detected, although the confidence intervals do not exclude modest increases in contamination. Full results are given in S1 Table.

### Knowledge and uptake of protective measures

Protective action was uncommon. Across all households, 18.1% (17.7 to 18.6) knew of measures to protect the drinking water source but only 9.2% (8.9 to 9.6) had taken any, and 18.9% (18.5 to 19.4) knew of measures to protect the toilet while 10.9% (10.6 to 11.2) had acted. Among households that knew of a measure, 40.5% (39.3 to 41.7) had acted for water and 48.8% (47.6 to 50.1) for sanitation. Uptake was higher among hazard-exposed households (12.7% compared with 7.9% for water) and rose with wealth, from 7.3% in the poorest quintile to 11.0% in the richest. In the adjusted models (Table 6), having experienced a hazard was associated with protective action for water (1.58, 1.46 to 1.71) and for sanitation (1.35, 1.25 to 1.45), while urban households were less likely to have acted than rural ones (0.79, 0.72 to 0.88 and 0.74, 0.68 to 0.82). Variation between divisions was large, with Barishal standing at 3.63 (3.22 to 4.10) for water and 4.40 (3.97 to 4.88) for sanitation relative to Dhaka.

## Discussion

This study examined which households lost their main drinking water source during natural hazards in Bangladesh, what determined that loss, what they used in its place, and how this compared with what happened when the toilet facility became unusable. Hazard damage to water and sanitation infrastructure is well recognised, but what households do once a service stops working has rarely been measured at national scale. That decision, rather than the interruption itself, determines whether a disrupted service becomes a health risk.

In this nationally representative sample, 27.6% of households had experienced at least one natural hazard in the previous 12 months, and 27.2% of those households could not continue using their main drinking water source. Existing Bangladeshi evidence on this question comes mainly from the south-west coastal belt, where studies after Cyclone Aila described damaged and salinised sources [6], and where measurement of ponds and groundwater has linked cyclone landfall to lasting salinisation of drinking water [3]. Our national estimates indicate that the problem is not confined to the saline coast. After adjustment, the highest odds of losing a water source were in Chattogram (adjusted odds ratio 2.70), followed by Mymensingh (1.71), Sylhet (1.70) and Rangpur (1.59), which are hill, haor and drought-prone regions rather than the saline belt. The difference is likely to reflect study design. A single-event coastal assessment captures the hazard that is most visible in that place, whereas a national survey with a 12-month recall captures the hazards that most often interrupt supply across the country.

The strongest determinant of losing a water source was not the hazard but the source itself. Households using an improved main source had less than a third of the odds of losing it (adjusted odds ratio 0.28, 95% CI 0.21 to 0.38), an adjusted risk difference of -27.1 percentage points. This estimate was adjusted for wealth, education, residence, division and household size, so it is not a restatement of poverty. It is nonetheless cross-sectional, and improved sources differ from unimproved ones in ways the survey does not record, including depth, age, construction quality and siting relative to the floodplain. Part of the association is likely to reflect those attributes rather than the classification itself. The finding should therefore be read as evidence that the physical characteristics bundled into an improved source confer resilience, not that reclassifying a source would confer it.

Among the hazards, tidal surge produced the largest adjusted increase in both the odds and the absolute risk of losing a water source, followed by drought and then flood, while windstorm or cyclone was associated with lower odds (0.43, 95% CI 0.39 to 0.48). This inversion is not a protective effect of wind. A likely explanation is the difference in which assets each hazard damages: wind destroys dwellings, roofs and latrine superstructures but leaves groundwater and the tube wells drawing on it largely intact [2]. Surge was reported by only 1.0% of households compared with 10.7% for drought, so drought accounts for far more lost water sources nationally even though its effect per household is slightly smaller. An index that treats hazard exposure as a single quantity would miss both points, and would direct preparedness towards the hazards that are most visible rather than those that most often interrupt supply.

The clearest finding of this analysis is the difference between the two services. Of households that had to replace a drinking water source, 2.8% used an unimproved alternative; of those that had to replace a toilet, 41.0% moved to an unimproved facility or to open defecation. Among the 1,279 households that lost both services during the same 12-month period, the within-household difference was 36.2 percentage points (95% CI 32.5 to 39.9). Because these are the same households experiencing the same events, with wealth, location and education held constant by design rather than by adjustment, the difference is most plausibly a property of how the two services are built, although differences in questionnaire routing and classification between the services may also contribute.

Drinking water in Bangladesh is supplied by a dense, distributed and largely privately owned stock of tube wells [2], and the alternatives households named reflect that. Four in ten moved to a shallow tube well, two in ten to a deep tube well and one in six to a neighbour’s piped supply, with packaged water and rainwater accounting for much of the remainder. A lost source has substitutes within walking distance, and those substitutes sit on the same rung of the service ladder or higher. A household toilet has no equivalent. It is a single fixed structure on one plot serving one household, and when it fails the options that remain are a neighbour’s facility, which depends on that neighbour’s willingness, or something improvised. One in six households moved to a hanging latrine and one in nine to no facility at all. In a country where open defecation has been reduced to a very low level [7], these figures represent a reversal that is concentrated in the period after a hazard and invisible to monitoring that measures coverage only under normal conditions. Recent multi-country work on the flood resilience of household sanitation reached a similar conclusion, identifying the absence of a usable fallback as central to sanitation failure [4].

Protective action was uncommon. Fewer than one household in five knew of any measure to protect its drinking water source or its toilet, and fewer than half of those who knew had acted. Uptake increased with household wealth, from 7.3% in the poorest to 11.0% in the richest quintile. Having experienced a hazard was associated with having acted, for water (adjusted odds ratio 1.58) and for sanitation (1.35), which suggests that much protective action follows damage rather than preventing it. Urban households were less likely to have acted than rural households for both services (0.79 and 0.74). This is consistent with urban water supply and sanitation depending more on municipal systems and less on the household: the measures the question asks about are largely household-level actions, and a household connected to a utility has fewer of them available. The size of the gap between knowing and acting suggests that information campaigns alone are unlikely to close it.

Hazard exposure showed no association with *Escherichia coli* in either source water or household drinking water, and with about 6,000 tested samples the confidence intervals exclude large increases in contamination but not modest ones. Two considerations limit what can be concluded from them. Samples were taken at interview rather than during the hazard, so the analysis tests whether hazard exposure leaves a lasting signature in water quality, not whether quality deteriorates while a source is disrupted. The background level of contamination is also high enough to make any hazard-related increment difficult to detect: *E. coli* was present in 47.6% of source samples and in 84.5% of samples taken from a glass of household drinking water. That near doubling between the source and the point of use reproduces at national scale a pattern established by systematic review two decades ago, that microbiological quality deteriorates substantially after collection [12]. For most households in this survey, how water is handled between the source and the glass matters more for its safety than whether a hazard affected the source.

Three implications follow. First, a usable fallback should become an explicit design objective for household sanitation, in the way that it already exists, unplanned, for water. This could mean communal facilities prepared in advance in hazard-prone unions, raised or flood-tolerant containment where the water table and flood depth make conventional pits untenable, or an agreed place to go when the household toilet fails, in place of the hanging latrine and the field that households currently resort to [4,13]. Second, the resilience value of improved water sources argues for protecting the stock that already exists rather than only extending coverage [14], because the source a household already has is the largest single determinant of whether it keeps a safe supply through a hazard. Third, monitoring should capture service continuity and not only service level. A household recorded as using an improved source and an improved toilet in a normal month may spend part of the year doing neither, and the climate-resilience module introduced in this survey round is the first national instrument in Bangladesh able to detect that.

### Strengths and limitations

The strengths of this study are the size and national representativeness of the sample, the measurement of disruption and substitution in the same households, and the paired comparison between water and sanitation within households that lost both services, which removes confounding by household characteristics rather than adjusting for it. The derived primary outcome reproduced the published national estimate exactly, which supports the derivation.

Several limitations should be considered. Hazard exposure was self-reported over a 12-month recall period and was not linked to measured meteorological or flood-extent data; households that suffered more severe consequences may report exposure more completely, which would inflate the association between exposure and disruption. The design is cross-sectional and based on a single survey round, so no causal claim is made, and the duration of disruption, the distance and cost of the alternatives, who within the household bore the additional burden, and any health consequences are all unmeasured. Households could name more than one alternative, so the distributions are not mutually exclusive and we cannot identify which alternative was used mainly or for how long. The sanitation questions were asked only of households reporting an excreta release event or a hazard affecting the toilet, so the prevalence of an unusable toilet describes a selected group and is not comparable with the water denominators; the water and sanitation comparison was therefore confined to the proportion of substitutes that were unimproved and to the paired subsample. Responses of other could not be classified and were excluded for both services; because such responses were commoner for sanitation than for water, this choice makes the reported difference smaller, and counting them as unimproved widens it from 36.2 to 38.8 percentage points. Finally, the water quality subsample was not designed to represent hazard-affected households, and the *E. coli* analysis should be read as a bounded null rather than as evidence that hazards never affect water quality.

## Conclusion

Natural hazards interrupted the main drinking water source of more than a quarter of the Bangladeshi households that experienced them, and the likelihood of that interruption depended more on the type of source than on the type of hazard. Almost all affected households replaced the lost source with another improved source. Sanitation behaved differently: among households that lost both services during the same period, the substitute facility was unimproved or open defecation 36 percentage points more often than the substitute water source was unimproved. Household water supply in Bangladesh has alternatives within reach and household sanitation does not, and that difference, rather than the severity of any single hazard, is what determines whether a service failure becomes a health risk. Policy for climate-resilient water and sanitation should protect the improved water sources that make safe substitution possible and provide a fallback for household sanitation, where at present there is none.

## Supporting information

Check_list

## Data Availability

The data underlying this study are third-party data from the Bangladesh Multiple Indicator Cluster Survey 2025, conducted by the Bangladesh Bureau of Statistics with UNICEF. The authors are not permitted to redistribute them. The data are available to researchers who register with and are approved by the UNICEF MICS programme (https://mics.unicef.org/surveys); the authors had no special access privileges.

## Acknowledgments

We thank the Bangladesh Bureau of Statistics and UNICEF Bangladesh for conducting the Bangladesh Multiple Indicator Cluster Survey 2025, and the UNICEF MICS programme for making the data available.

## Supporting information

**S1 Table. *Escherichia coli* in source water and in household drinking water, by hazard exposure.**

**S1 Checklist. STROBE checklist for cross-sectional studies.**

