## Supplementary material for "Disruption of household drinking water and sanitation during natural hazards in Bangladesh: a nationally representative cross-sectional analysis of the 2025 Multiple Indicator Cluster Survey": Supplimentary table

**S1 Table. *Escherichia coli* in source water and in household drinking water, by hazard exposure, Bangladesh MICS 2025.**

| **Measure** | **All tested, % (95% CI)** | **Hazard-exposed, % (95% CI)** | **Not exposed, % (95% CI)** | **Adjusted OR (95% CI)** |
| --- | --- | --- | --- | --- |
| **Source water (n = 5999)** |  |  |  |  |
| Less than 1 CFU/100 mL | 52.4 (50.9 to 54.0) |  |  |  |
| 1 to 10 CFU/100 mL | 28.6 (27.2 to 30.0) |  |  |  |
| 11 to 100 CFU/100 mL | 13.5 (12.5 to 14.5) |  |  |  |
| More than 100 CFU/100 mL | 5.4 (4.8 to 6.1) |  |  |  |
| Any *E. coli* (>=1 CFU/100 mL) | 47.6 (46.0 to 49.1) | 49.8 (47.0 to 52.6) | 46.7 (44.9 to 48.5) | 1.10 (0.96 to 1.27); P=0.166 |
| High contamination (>10 CFU/100 mL) | 18.9† | 19.3 (17.2 to 21.3) | 18.8 (17.4 to 20.3) | 0.98 (0.82 to 1.16); P=0.815 |
| **Household drinking water (point of use) (n = 6048)** |  |  |  |  |
| Less than 1 CFU/100 mL | 15.5 (14.3 to 16.6) |  |  |  |
| 1 to 10 CFU/100 mL | 23.6 (22.4 to 24.9) |  |  |  |
| 11 to 100 CFU/100 mL | 33.0 (31.7 to 34.4) |  |  |  |
| More than 100 CFU/100 mL | 27.8 (26.6 to 29.1) |  |  |  |
| Any *E. coli* (>=1 CFU/100 mL) | 84.5 (83.4 to 85.7) | 86.8 (84.9 to 88.7) | 83.7 (82.2 to 85.1) | 1.03 (0.84 to 1.26); P=0.804 |
| High contamination (>10 CFU/100 mL) | 60.8† | 64.8 (62.1 to 67.6) | 59.4 (57.6 to 61.2) | 1.04 (0.90 to 1.22); P=0.577 |

Counts are colony-forming units per 100 mL. Overall values in the All tested column for any contamination are the complement of the less than 1 CFU/100 mL category. †Sum of the two highest categories; confidence interval not shown. Adjusted for residence, division, wealth quintile, education of the household head and whether the main source is improved. Estimates use the source and household water quality weights respectively. Results were similar when exposure was defined as reporting that the main source had been affected and as being unable to continue using it. OR, odds ratio.
