## Supplementary material for "Disruption of household drinking water and sanitation during natural hazards in Bangladesh: a nationally representative cross-sectional analysis of the 2025 Multiple Indicator Cluster Survey": Check_list

**S1 Checklist. STROBE Statement—Checklist of items that should be included in reports of cross-sectional studies**

Journal: PLOS Water

*Page and line numbers refer to the main manuscript file with continuous line numbering.*

| **Section/Topic** | **Item No** | **Recommendation** | **Page No** | **Line No** | **Where reported in the manuscript** |
| --- | --- | --- | --- | --- | --- |
| **Title and abstract** | | | | | |
| **Title and abstract** | 1 | (a) Indicate the study’s design with a commonly used term in the title or the abstract | 1; 2 | 2–4; 21–36 | Title (“a nationally representative cross-sectional analysis”); Abstract |
|  |  | (b) Provide in the abstract an informative and balanced summary of what was done and what was found | 2 | 21–36 | Abstract (background, methods, principal findings and significance) |
| **Introduction** | | | | | |
| **Background/rationale** | 2 | Explain the scientific background and rationale for the investigation being reported | 3–4 | 38–74 | Introduction |
| **Objectives** | 3 | State specific objectives, including any prespecified hypotheses | 4 | 66–74 | Introduction, final paragraph (study aims) |
| **Methods** | | | | | |
| **Study design** | 4 | Present key elements of study design early in the paper | 4 | 76–86 | Methods, Study design and data source |
| **Setting** | 5 | Describe the setting, locations, and relevant dates, including periods of recruitment, exposure, follow-up, and data collection | 4 | 76–86 | Study design and data source (Bangladesh MICS 2025, Bangladesh Bureau of Statistics with UNICEF; fieldwork January–June 2025) |
| **Participants** | 6 | (a) Give the eligibility criteria, and the sources and methods of selection of participants | 4; 6 | 76–86; 106–111 | Study design and data source (stratified two-stage cluster sampling); Study population |
| **Variables** | 7 | Clearly define all outcomes, exposures, predictors, potential confounders, and effect modifiers. Give diagnostic criteria, if applicable | 6–9 | 112–188 | Natural hazard exposure; Operational definitions (exposure, primary and secondary outcomes, sanitation comparator); Covariates. No effect modifiers were examined |
| **Data sources/ measurement** | 8* | For each variable of interest, give sources of data and details of methods of assessment (measurement). Describe comparability of assessment methods if there is more than one group | 6–8 | 112–181 | Natural hazard exposure; Operational definitions (JMP classification of sources and facilities; E. coli measurement); Denominator for the sanitation comparator |
| **Bias** | 9 | Describe any efforts to address potential sources of bias | 6; 8; 26 | 123–125; 170–181; 466–483 | Self-reported exposure and recall; selected denominator for sanitation; Limitations (reporting, routing, classification of ‘other’) |
| **Study size** | 10 | Explain how the study size was arrived at | 4–6 | 76–86; 106–111 | Whole interviewed sample of the national survey (no sample size calculation); Fig 1 |
| **Quantitative variables** | 11 | Explain how quantitative variables were handled in the analyses. If applicable, describe which groupings were chosen and why | 9 | 182–188 | Covariates (residence, division, wealth quintile, education of household head, household size categories, improved source) |
| **Statistical methods** | 12 | (a) Describe all statistical methods, including those used to control for confounding | 9–10 | 189–221 | Statistical analysis (survey-weighted logistic regression, marginal standardisation for risk differences, paired comparison) |
|  |  | (b) Describe any methods used to examine subgroups and interactions | — | — | Not applicable: no subgroup or interaction analyses were performed |
|  |  | (c) Explain how missing data were addressed | 10 | 214–216 | Statistical analysis (complete case analysis; missingness 0.2% for the primary outcome and below 1.5% for protective measures) |
|  |  | (d) If applicable, describe analytical methods taking account of sampling strategy | 9 | 189–198 | Statistical analysis (sample weights, clusters, strata, Taylor linearisation, subpopulation estimation, 3,018 degrees of freedom) |
|  |  | (e) Describe any sensitivity analyses | 10 | 209–213 | Paired comparison; sensitivity analysis counting ‘other’ as unimproved for sanitation (see also Operational definitions) |
| **Results** | | | | | |
| **Participants** | 13* | (a) Report numbers of individuals at each stage of study—eg numbers potentially eligible, examined for eligibility, confirmed eligible, included in the study, completing follow-up, and analysed | 4–5; 11 | 76–87; 234–246 | Study design and data source; Results, Hazard exposure and household characteristics; Fig 1 |
|  |  | (b) Give reasons for non-participation at each stage | 5 | 87 | Fig 1 (households not interviewed, not answering, or naming no classifiable alternative at each step) |
|  |  | (c) Consider use of a flow diagram | 5 | 87 | Fig 1 (derivation of the analytic sample and each analysis subsample) |
| **Descriptive data** | 14* | (a) Give characteristics of study participants (eg demographic, clinical, social) and information on exposures and potential confounders | 11–12 | 234–247 | Results, Hazard exposure and household characteristics; Table 1 |
|  |  | (b) Indicate number of participants with missing data for each variable of interest | 10; 14 | 214–216; 264 | Statistical analysis (missingness); Table 3 (denominator for each outcome) |
| **Outcome data** | 15* | Report numbers of outcome events or summary measures | 13–21 | 254–362 | Results; Tables 2, 3 and 5; Fig 3; S1 Table |
| **Main results** | 16 | (a) Give unadjusted estimates and, if applicable, confounder-adjusted estimates and their precision (eg, 95% confidence interval). Make clear which confounders were adjusted for and why they were included | 15 | 269–292 | Determinants of losing the main drinking water source; Table 4; Fig 2 (adjusted odds ratios; covariates listed in Covariates, lines 182–188) |
|  |  | (b) Report category boundaries when continuous variables were categorized | 9; 12 | 182–188; 247 | Covariates; Table 1 (category boundaries) |
|  |  | (c) If relevant, consider translating estimates of relative risk into absolute risk for a meaningful time period | 15 | 269–292 | Adjusted risk differences in percentage points (Table 4) |
| **Other analyses** | 17 | Report other analyses done—eg analyses of subgroups and interactions, and sensitivity analyses | 16–21 | 294–362 | What households used instead; paired comparison; water quality; protective measures; Tables 5 and 6; S1 Table |
| **Discussion** | | | | | |
| **Key results** | 18 | Summarise key results with reference to study objectives | 21–22 | 363–380 | Discussion, first two paragraphs |
| **Limitations** | 19 | Discuss limitations of the study, taking into account sources of potential bias or imprecision. Discuss both direction and magnitude of any potential bias | 26 | 466–483 | Strengths and limitations |
| **Interpretation** | 20 | Give a cautious overall interpretation of results considering objectives, limitations, multiplicity of analyses, results from similar studies, and other relevant evidence | 22–26 | 370–459 | Discussion |
| **Generalisability** | 21 | Discuss the generalisability (external validity) of the study results | 26 | 460–465 | Strengths and limitations (national representativeness) |
| **Other information** | | | | | |
| **Funding** | 22 | Give the source of funding and the role of the funders for the present study and, if applicable, for the original study on which the present article is based | — | — | Funding is declared in the submission system’s Financial Disclosure section, as PLOS Water requires (no specific funding) |

*Give information separately for exposed and unexposed groups.

**Note:** An Explanation and Elaboration article discusses each checklist item and gives methodological background and published examples of transparent reporting. The STROBE checklist is best used in conjunction with this article (freely available on the websites of PLoS Medicine at http://www.plosmedicine.org/, Annals of Internal Medicine at http://www.annals.org/, and Epidemiology at http://www.epidem.com/). Information on the STROBE Initiative is available at https://www.strobe-statement.org.
